# Predicted Efficacy and Effectiveness of Standardized Treatment Protocols for Hypertension in HEARTS in the Americas: A Modelling Study of Therapeutic Inertia, Team-Based Care, and Pill Burden

**DOI:** 10.64898/2026.12.12.26370331

**Authors:** Gautam Satheesh, Mariana L Rodríguez de la Cerda, Andres Rosende, Abdul Salam, Andrew E Moran, Nelson Wang, Niamh Chapman, Paul K Whelton, Jeffrey W Brettler, Donald J DiPette, Aletta E Schutte, Anthony Rodgers, Pedro Ordunez

## Abstract

**Background:** Standardized treatment protocols (STPs) underpin hypertension control programs, including WHO HEARTS. Their comparative blood pressure (BP)-lowering effects under varying implementation conditions remain unclear.

**Objectives:** To estimate the BP-lowering efficacy and implementation-adjusted effectiveness of STPs across the Americas and selected global settings.

**Methods:** Using BPModel.org (derived from 484 randomized trials) we modelled systolic BP (SBP)-lowering trajectories for 28 HEARTS in the Americas STPs, incorporating protocol-specified regimens, steps, and follow-up intervals. We estimated efficacy assuming full treatment escalation and implementation-adjusted effectiveness accounting for therapeutic inertia (trial-derived usual-care and real-world HEARTS scenarios), team-based care, and pill burden-related nonadherence. We estimated 10-year cardiovascular disease (CVD) risk reduction with and without statin therapy. HEARTS 2.0 was compared with eight selected international STPs.

**Results:** Initial combination therapy yielded greater early SBP reductions than monotherapy. Maximal reductions ranged from 23–33 mmHg, mostly within four months. HEARTS 2.0 achieved an estimated 29 mmHg reduction by 2.5 months. Therapeutic inertia attenuated reductions to 9–20 mmHg, particularly in STPs with more steps. Non-physician titration increased reductions to 21–31 mmHg. Pill burden further attenuated reductions, particularly in separate-pill STPs (mean loss: 4.2 mmHg). CVD risk reductions increased from 17–34% with BP-lowering alone to 43–54% and 50–60% with moderate- and high-intensity statins, respectively. Global comparisons similarly favored faster, initial combination-based STPs.

**Conclusion:** STP design and implementation factors jointly shape projected BP-lowering benefits. Effective initial regimens and timely intensification, supported by team-based care, low pill burden, and integrated cardiovascular risk management may accelerate hypertension control.

## INTRODUCTION

Despite decades of evidence supporting benefits of blood pressure (BP) lowering, relatively inexpensive medicines, and established treatment guidelines, hypertension control remains low globally.(1) This persistent gap is particularly consequential in low- and middle-income countries, where more than 1.3 billion people with hypertension live, health systems are often under-resourced, and nearly two-thirds of hypertension-attributed deaths occur.(2)

In 2016, the World Health Organization (WHO) launched the HEARTS Initiative, now implemented in more than 40 countries and reaching over 34 million individuals with hypertension. (3, 4) HEARTS provides a standardized approach to cardiovascular disease (CVD) management in primary care through six components: healthy-lifestyle counselling, evidence-based standardized treatment protocols (STPs), access to essential medicines and technology, risk-based cardiovascular disease management, team-based care, and systems for monitoring.(3, 4)

The Pan American Health Organization (PAHO) HEARTS in the Americas program, the regional adaptation of the WHO HEARTS, has further operationalized these principles through country-adapted ‘clinical pathways’.(5) Building on this experience, HEARTS 2.0 extends these pathways to integrated cardiovascular–kidney–metabolic care, while retaining hypertension as the entry point.(6)

Clinical pathways, particularly their STPs, form the backbone of HEARTS delivery and help translate evidence into routine practice. STPs are stepwise, medicine- and dose-specific algorithms designed to simplify treatment, reduce therapeutic inertia and unwarranted clinical variation, support team-based care, and make medicine procurement more predictable.(7) Reflecting adaptation to local contexts, STPs differ across countries in their design, including the medicines and doses, sequence and timing of intensification, and number of treatment steps.(8) Although STP-based care has outperformed usual care in clinical trials,(9) there has been little comparative evaluation of the predicted effects of different STP designs on BP lowering or CVD risk reduction, or of how implementation factors, such as therapeutic inertia, may modify these effects. We therefore modelled the BP-lowering efficacy of all the STPs used in HEARTS in the Americas and their predicted effectiveness under alternative implementation scenarios.

## METHODS

BPModel.org, developed by The George Institute for Global Health, estimates BP-lowering efficacy of antihypertensive regimens using a meta-analysis of 484 double-blind, placebo controlled randomized trials.(10, 11) Using BPModel.org (accessed August–September 2026), we modelled systolic BP (SBP)-lowering trajectories and 10-year CVD risk reductions for STPs over time, under different treatment-progression scenarios, and examined the effects of team-based care and pill burden. Principal model assumptions are summarized in Table 1.

**Table 1:**
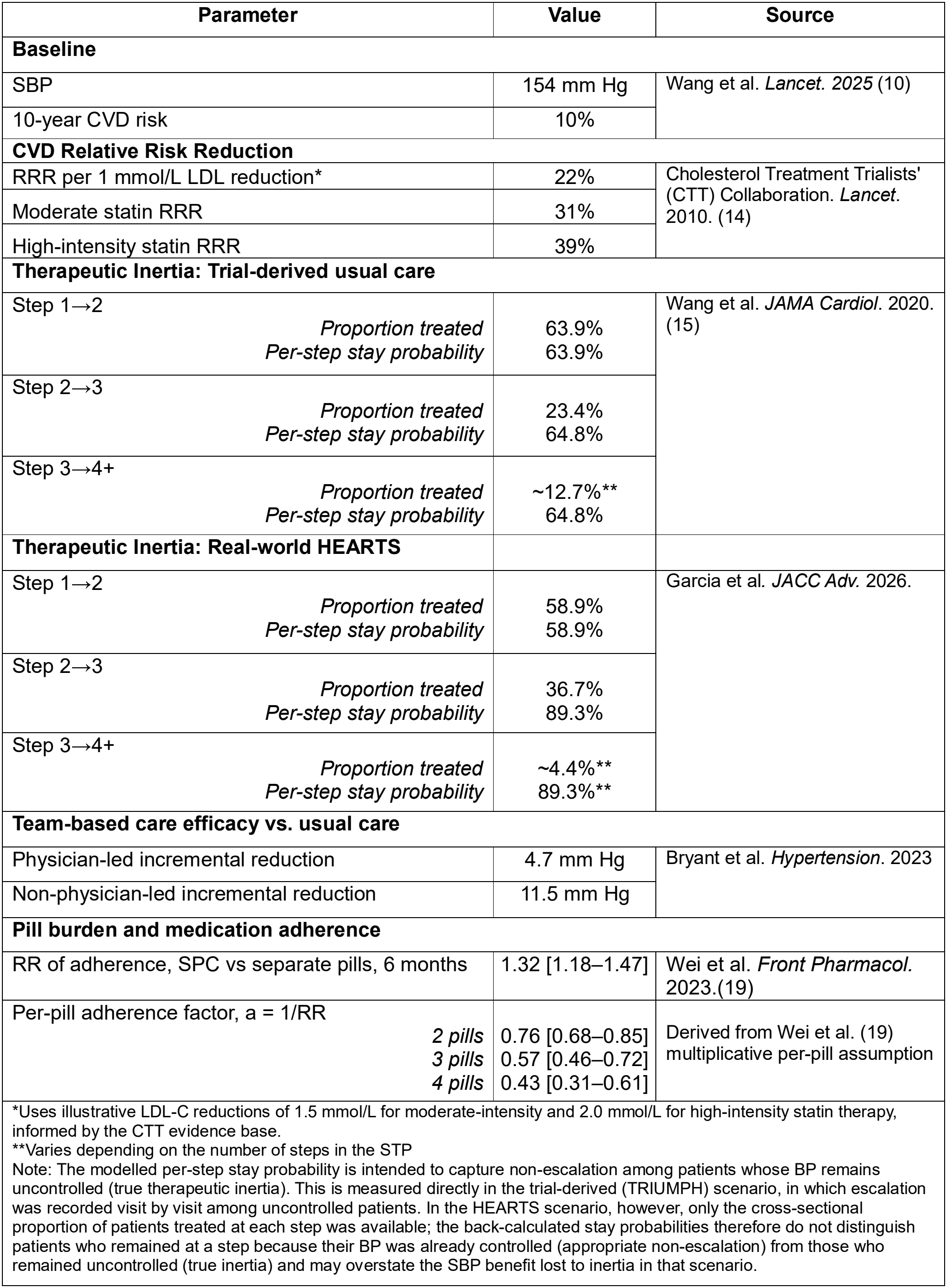
Principal model inputs.

### Efficacy of the STPs

#### Medicines and treatment steps

We obtained the latest available STP from countries implementing HEARTS in the Americas from the PAHO website,(5) supplemented by consultation with PAHO staff. STPs available up to July 15, 2026, were included (Supplementary File S1). HEARTS 2.0 was included separately as a regional framework guiding future STP development and revision in the Americas.

From each STP, we extracted data on the antihypertensive medicines and doses at each step, number of treatment steps, and the follow-up intervals between them. Each step represents an escalation in therapy (a dose increase, addition of another antihypertensive medicine, or both) when BP remains above target.

#### BP-lowering efficacy

For every step of each STP, the medicines and doses were entered into BPModel.org to obtain placebo-subtracted estimates of SBP and diastolic BP reduction with 95% confidence intervals (CIs). Where the exact dose was unavailable in BPModel.org, the closest available dose was used. (Supplementary Table S1)

In the absence of baseline BP data from HEARTS in the Americas, baseline SBP was set at 154 mm Hg for all countries, reflecting the trials underpinning BPModel.org.(10)

We generated SBP-lowering trajectories using the intensification intervals specified in each STP. Under the full-escalation efficacy scenario, all patients progressed to the final treatment step, irrespective of whether BP control might have been achieved earlier. The estimated reduction associated with each regimen was assumed to apply once that step was reached. Maximal BP-lowering efficacy was defined as the reduction at the final treatment step.

#### 10-year cardiovascular disease risk reduction

Step-specific relative risk reductions (RRRs) attributable to BP lowering were derived from BPModel.org, assuming a baseline intermediate 10-year CVD risk of 10%. These estimates were weighted by the modelled proportion of patients ending treatment progression at each step under the real-word HEARTS scenario (see below) and summed.

The RRRs attributable to BP lowering and statin therapy were combined multiplicatively:

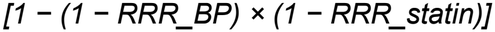

This assumes independent proportional effects, consistent with evidence that the benefits of statin therapy and BP lowering are independent of baseline BP and LDL cholesterol, respectively.(12, 13)

Statin effects were derived from the Cholesterol Treatment Trialists’ (CTT) estimate of 22% RRR per 1 mmol/L reduction in LDL cholesterol, applied multiplicatively. (14) Based on the assumptions in Table 1, RRRs of 31% and 39% were applied for moderate- and high-intensity statin therapy, respectively.

### Implementation-adjusted effectiveness of the STPs

#### Effect of therapeutic inertia

To reflect implementation constraints, we modelled incomplete treatment progression using published estimates.(15, 16) At each treatment step, a ’stay’ probability determined the proportion of patients who did not progress to the next step. Patients not escalated remained at their current step for the remainder of the modelling period (up to six months). The proportion reaching each successive step therefore depended on the proportion reaching the preceding step and its probability of escalation. Overall SBP reduction was calculated by weighting regimen-specific SBP reductions by the modelled proportion of patients at each treatment step. We modelled treatment progression using two scenarios (Table 1):

#### (i) Trial-derived usual-care scenario

Therapeutic inertia was parameterized from the TRIUMPH trial’s usual-care arm, which included scheduled visits at randomization, Week 6, Week 12, and Month 6.(15) Stay probabilities were calculated as the proportion of patients with uncontrolled BP who were not intensified at the relevant visit. These were 63.9% for the Step 1→2 transition and 64.8% for Step 2→3. For STPs with additional treatment steps, the 64.8% stay probability was applied to subsequent transitions. These probabilities were applied per treatment-step transition rather than per unit of time, with transition timing determined by each STP’s specified follow-up intervals.

#### (ii) Real-world HEARTS scenario

Treatment progression was parameterized using observed treatment-step distributions from HEARTS programs in Bangladesh, Ethiopia, Nigeria, and the Philippines.(16) Unlike the TRIUMPH scenario, these cross-sectional data included both controlled and uncontrolled patients and therefore were used as a proxy for incomplete treatment progression rather than a direct measure of therapeutic inertia. BP control across the four programs ranged from 3% to 18%, with most treated patients remaining at the early treatment steps.(16) This is consistent with estimates elsewhere including high-income countries, but not sufficient to establish substantial therapeutic inertia.(16, 17)

Treatment-step distributions were pooled across the four programs, weighted by the number of treated patients, and used to derive conditional stay probabilities (Supplementary Table S1). In the pooled sample, 59% of treated patients were receiving treatment at Step 1, 37% at Step 2, and fewer than 5% at Step 3 and beyond.

Because these programs reported cross-sectional treatment step distribution rather than visit-by-visit escalation rates, the conditional proportion remaining at step *k* was calculated as:

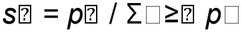

where *p* ⍰ is the proportion of treated patients currently at step *k* and the denominator is the proportion at step *k* or any subsequent step.

These probabilities were used to model incomplete treatment progression. This scenario served as the implementation baseline for team-based care and pill burden analyses.

#### Effect of team-based care

The model incorporated estimates from the meta-analysis by Bryant et al. of team-based hypertension care versus usual care (19 randomized controlled trials, 5,993 participants in the US).(18) At 6 months, incremental reductions were 4.7 mm Hg (95% CI 1.4–8.1) for team-based care with physician titration and 11.5 mm Hg (95% CI 7.4–15.7) for non-physician titration. These estimates were derived from separate random-effects meta-analyses and do not represent a head-to-head comparison between physician and non-physician titration.

The respective incremental reductions were added to each STP’s treatment step-weighted SBP reduction under the real-world HEARTS scenario. The increments were applied uniformly across STPs, assuming independence from the pharmacological regimen. Estimates were not constrained by each STP’s maximal pharmacological efficacy, as team-based care encompasses non-pharmacological interventions, including lifestyle counselling and adherence support.

#### Exploratory analysis of pill burden and medication adherence among patients

We explored the potential effect of pill burden on medication adherence and model-estimated SBP lowering. Daily pill burden was calculated at each treatment step, counting single-pill combinations (SPCs), separate tablets, and half-tablet doses as one pill each. Using a meta-analysis comparing adherence to SPCs versus free-equivalent combinations,(19) we modelled a multiplicative reduction in relative adherence with each additional pill. Assuming BP-lowering efficacy varied proportionally with adherence, we adjusted step-specific SBP reductions and weighted them by the treatment-step distribution under the real-world HEARTS scenario. Detailed calculations and assumptions are provided in the Supplementary Table S1.

### Comparison with other STPs globally

We compared HEARTS 2.0 with eight purposively selected international STPs representing different treatment strategies, geographic settings, and health system contexts: WHO 2021 monotherapy- and combination-based STPs, Hypertension Canada 2025, the USA (Kaiser Permanente and PRISMA), India (identical STP implemented in eight states), Nigeria, and Ethiopia. The latest available STPs were identified through WHO, Resolve to Save Lives, other similar resources, and expert consultation. We estimated full-escalation efficacy and implementation-adjusted effectiveness under the real-world HEARTS scenario using the same modelling assumptions as the Americas analysis and each STP’s specified intensification intervals.

### Uncertainty and sensitivity analysis

Regimen-specific 95% CIs for SBP reduction were obtained directly from BPModel.org but were not probabilistically propagated through downstream projections. Implementation uncertainty was explored using deterministic scenarios and sensitivity analyses. The 95% CI limits of the incremental SBP reductions for team-based care and the adherence RR for pill-burden were used to generate low and high scenarios. Bryant et al. was selected as the primary source for team-based care estimates because it provided effects stratified by medication titration authority at a fixed six-month time point, consistent with the timeframe of our model. To assess sensitivity to the choice of evidence source, we repeated the analysis using estimates from Mills et al., who reported SBP reductions of 6.2 (95% CI 4.2–8.1) mm Hg under team-based care with physician titration and 7.1 (95% CI 5.2–8.9) mm Hg with non-physician titration.(20) Statin-associated RRRs were treated as fixed assumptions. No formal statistical testing was performed because comparisons involved modelled projections rather than observed outcomes in comparative patient samples.

## RESULTS

### Baseline characteristics of STPs

We identified 28 STPs in the PAHO region, comprising 27 country- or territory-specific STPs and the regional HEARTS 2.0 pathway.

Every STP began treatment with a two-drug combination at the first step, except Anguilla, which used monotherapy. Most STPs reached their final regimen in 4 steps (range 3–5 steps). The final step generally comprised three medicines (a calcium channel blocker, a renin-angiotensin system inhibitor, and a thiazide/thiazide-like diuretic). HEARTS 2.0, Panama, and Barbados had spironolactone added as a fourth medicine for those remaining uncontrolled on triple therapy. Treatment intensification intervals were generally one month, except for Suriname, Panama, and HEARTS 2.0, which specified two-week intervals.

### Estimated efficacy

The magnitude and speed of estimated SBP reduction varied considerably across STPs. First-step SBP reductions ranged from 11–17 mm Hg with initial combination therapy, compared with 8 mm Hg (95% CI 5–9) with monotherapy in Anguilla (Figure 1).

**Figure 1:**
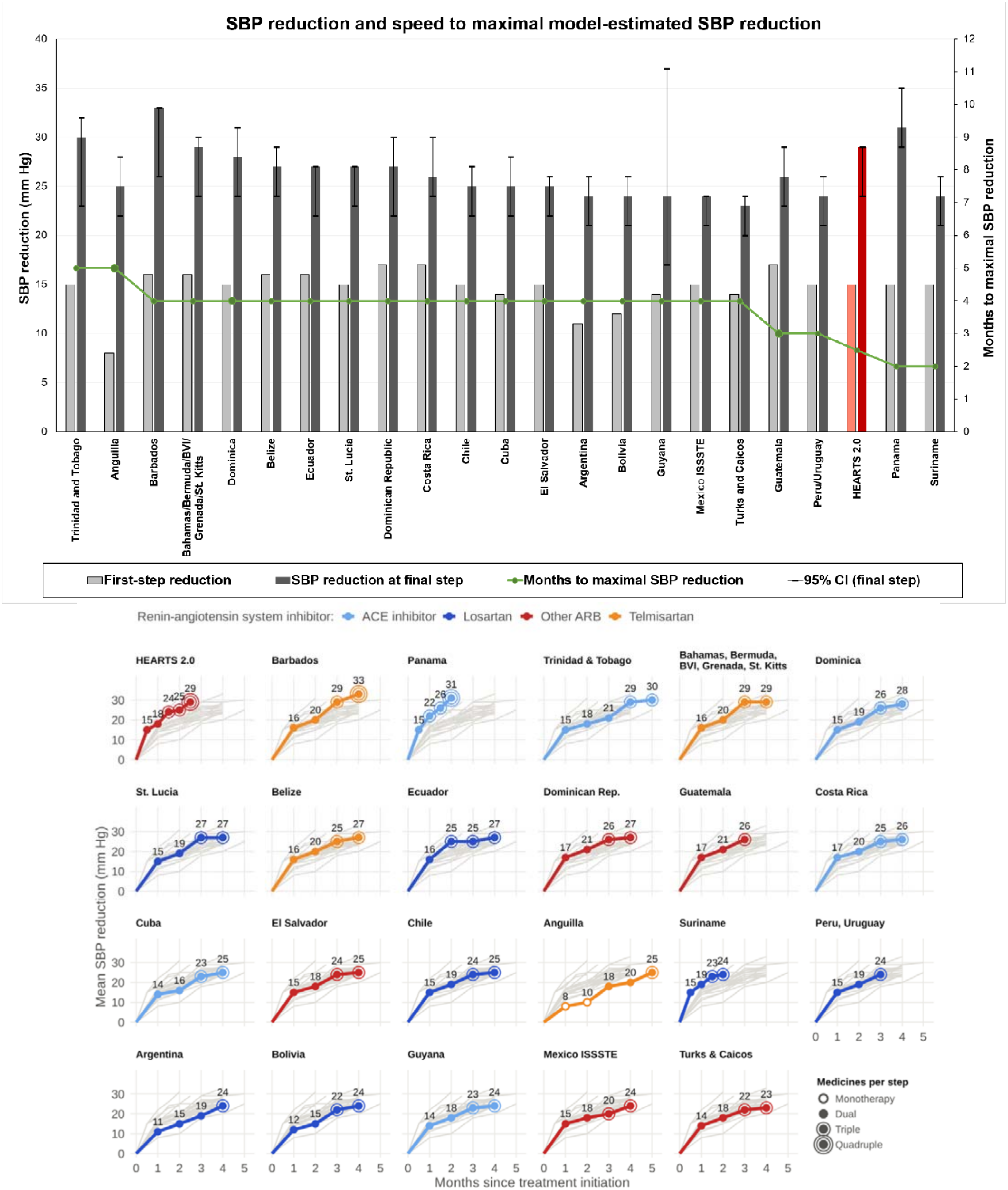
Model-estimated magnitude and timing of SBP reduction across STPs under full escalation

Across the 28 STPs, the fully titrated (maximal) SBP reductions at the final step ranged from 23 to 33 mm Hg (Figure 1), reflecting differences in the number, choice, and doses of medicines at the final treatment step. The largest final-step reductions were estimated for Barbados (33 mm Hg; 95% CI: 26–33), Panama (31 mm Hg; 29–35), and Trinidad and Tobago (30 mm Hg; 23–32), and the smallest for Turks and Caicos (23 mm Hg; 20–24). HEARTS 2.0 achieved an estimated maximal SBP reduction of 29 mm Hg (95% CI 24–29). Estimated diastolic BP reductions ranged from 6–11 mm Hg at the first step and 14–19 mm Hg at the final step.

Adding another medicine generally yielded larger incremental model-estimated SBP reductions than increasing the dose of an existing medicine. Adding spironolactone in the final step yielded an additional ∼4 mm Hg reduction in HEARTS 2.0, Panama, and Barbados.

Most STPs were estimated to reach their final treatment step within four months (Figure 1b). Among STPs specifying two-week intensification intervals, Panama and Suriname achieved estimated maximal SBP reductions of 31 and 24 mm Hg, respectively, at two months, while HEARTS 2.0 achieved 29 mm Hg at about 2.5 months. Anguilla and Trinidad and Tobago had the longest modelled times to reach their final step (5 months), yielding 25 and 30 mm Hg respectively. STPs with the longest time to the final step usually had longer intensification intervals or more treatment steps. Fewer treatment steps did not necessarily translate into greater maximal efficacy: Guatemala, Uruguay, and Peru reached their final regimens in three steps but yielded maximal reductions of 24–26 mm Hg.

Supplementary File S1 provides point estimates and 95% CIs for every treatment step.

### Estimated CVD Risk Reduction

From a baseline 10-year CVD risk of 10%, BP lowering alone (weighted for treatment progression under the real-world HEARTS scenario) was projected to produce a relative risk reduction of 17–34% across STPs, with larger SBP reductions corresponding to larger projected benefits. Adding a statin increased the projected combined benefit. Moderate-intensity statin lifted the RRR to 43–54%, and a high-intensity statin to 50–60% (Figure 2).

**Figure 2:**
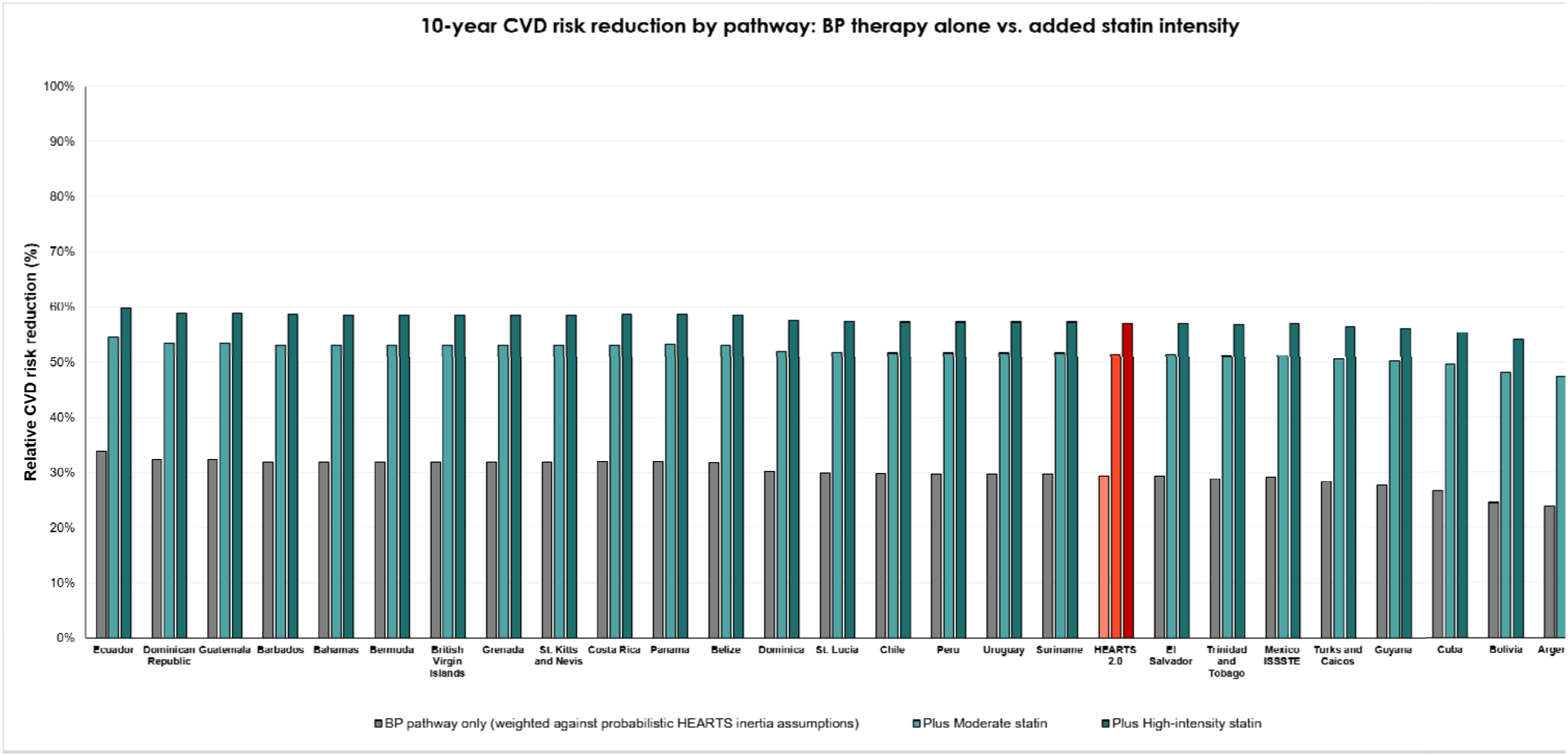
Model-estimated relative CVD risk reduction with BP lowering alone and combined with statin therapy under real world HEARTS scenario For each STP, the BP-pathway-only RRR was calculated as a therapeutic inertia-weighted average: the RRR associated with each treatment step’s regimen was multiplied by the probability that patients’ treatment ended at that step (i.e., the step at which treatment was not intensified thereafter) under the modelled treatment-progression assumptions, and these products were summed across steps. The combined effect with moderate- or high-intensity statin therapy was then estimated multiplicatively as 1 − (1 − RRR_BP) × (1 − RRR_statin).

### Effect of therapeutic inertia

Under both incomplete treatment-progression scenarios, estimated SBP-lowering trajectories flattened well below their maximal effects estimated under full escalation. In the trial-derived usual care scenario, estimated SBP reductions plateaued at about 10–19 mm Hg for most STPs, substantially below the 23–33 mm Hg estimated under full escalation. For the HEARTS scenario, estimated reductions ranged from 9–20 mm Hg, with Anguilla showing the smallest reduction (Figure 3).

**Figures 3:**
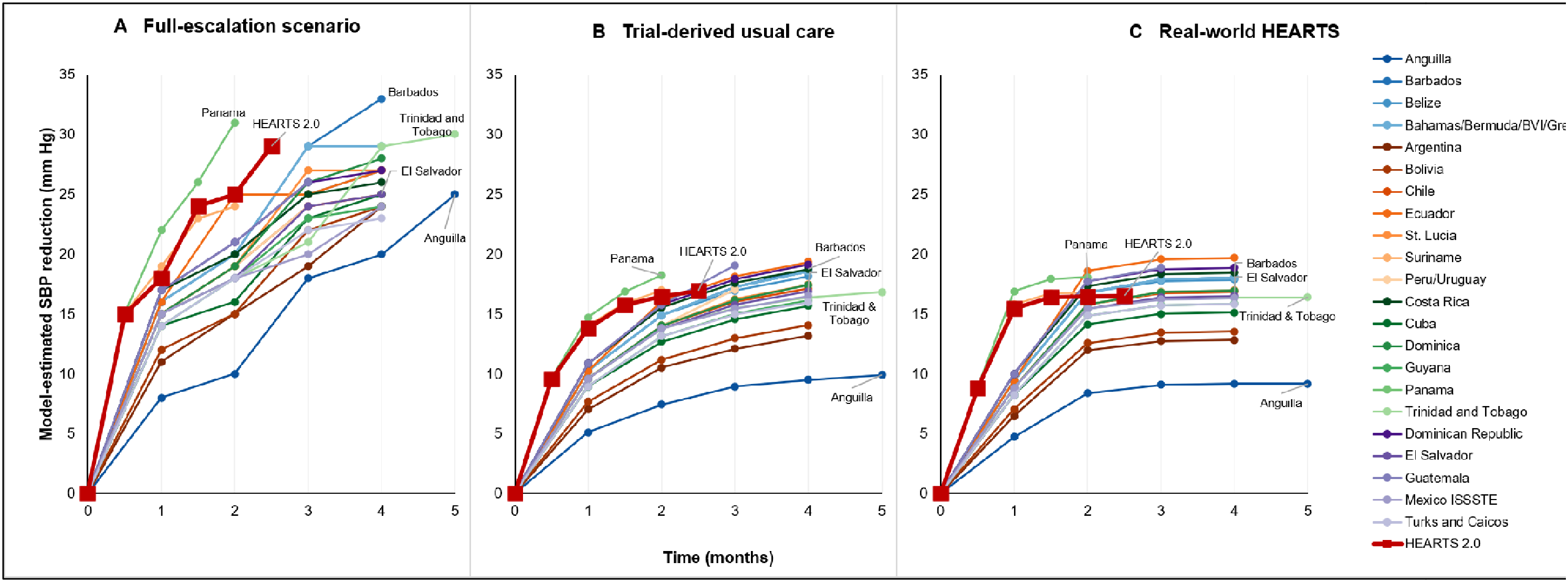
Modelled SBP-lowering trajectories under three treatment-progression scenarios: (i) Full escalation; (ii) trial-derived usual care; and (iii) real-world HEARTS. Seven STPs are labelled selectively for visualization, chosen to ensure maximal variation in SBP trajectory and estimated SBP reduction. Coloring is based on the renin–angiotensin-system inhibitor (RASi) used (telmisartan: blue; losartan: orange; angiotensin-converting enzyme inhibitor: green; other angiotensin-receptor blockers: purple) and does not denote comparative efficacy categories. The modelled per-step stay probability was intended to capture non-escalation among patients whose BP remained uncontrolled (true therapeutic inertia). This was reported directly in the trial-derived (TRIUMPH) scenario, but not in the HEARTS scenario, where only the cross-sectional proportion of patients treated at each step was available.

**Figure 4:**
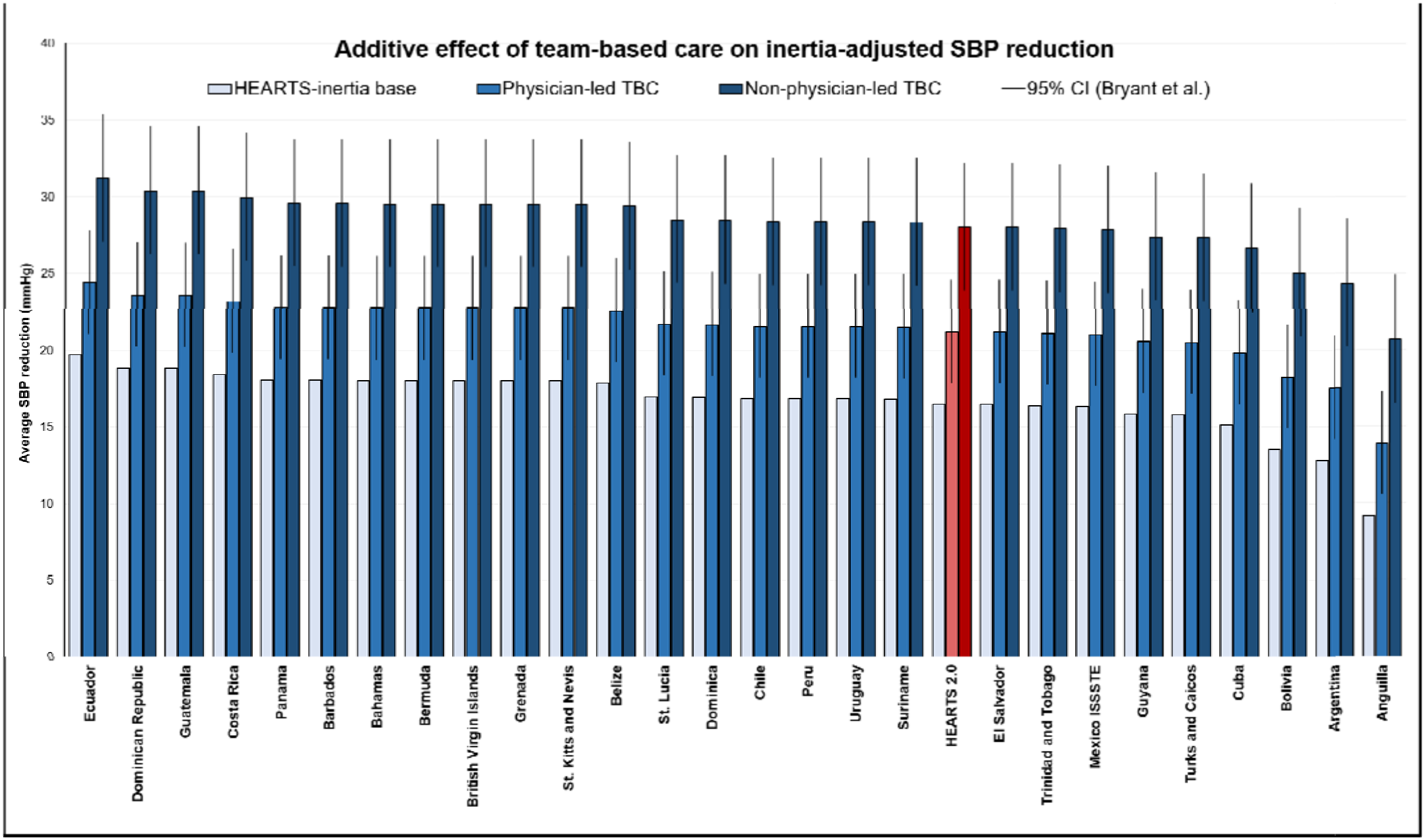
Modelled additive effect of the team-based care with physician or non-physician titration on SBP reduction under the real-world HEARTS scenario (therapeutic inertia-adjusted) Six-month incremental SBP reductions of 4.7 mm Hg and 11.5 mm Hg, respectively, were added to each STP’s average estimate under the real-world HEARTS treatment-progression scenario. Estimates were not constrained by each STP’s maximal pharmacological efficacy. Uncertainty bounds reflect the corresponding 95% confidence limits from Bryant et al. around the added team-based care effect only; they do not reflect combined uncertainty across other model inputs.

Because the model applied a probability of non-progression at each treatment-step transition, STPs with more steps had more opportunities for non-escalation and therefore retained less of their potential efficacy. The largest estimated incremental SBP reductions occurred at Steps 1 and 2, before the plateau.

### Effect of team-based care

Adding the published incremental effects of team-based care increased the model-estimated SBP reductions under the real-world HEARTS scenario. Team-based care with physician titration increased estimated SBP reductions from 9–20 mm Hg to 14–24 mm Hg, while team-based care with non-physician titration increased them to 21–31 mm Hg (Figure 5).

**Figure 5:**
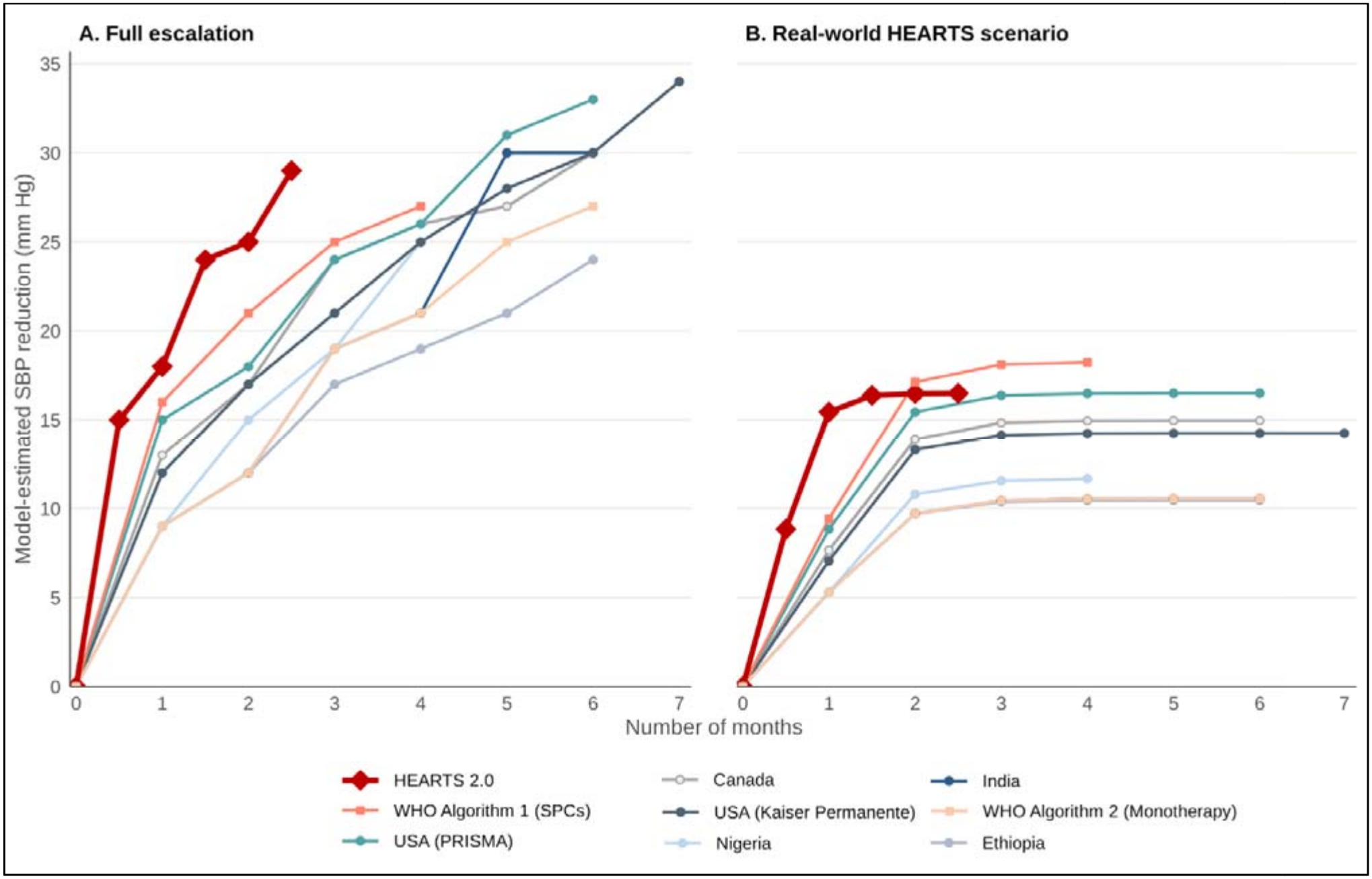
Model-estimated SBP-lowering effect of HEARTS 2.0 compared with selected international STPs: (a) under full escalation at protocol-specified treatment intervals; (b) adjusted for therapeutic inertia under real-world HEARTS scenario Both panels used the same baseline SBP and pharmacological assumptions. Treatment timing followed the intensification intervals specified in each STP, with simulation continuing until the final treatment step.

Sensitivity analyses using estimates from Mills et al. yielded greater SBP reductions with physician titration (15–26 mm Hg) and smaller reductions with non-physician titration (16–27 mm Hg), compared with Bryant’s estimates, narrowing the difference between titration models. [Supplementary Table S2]

### Comparison with STPs globally

Among the selected international comparators, STPs varied substantially in the speed and magnitude of model-estimated SBP lowering. STPs with initial combination therapy produced the largest early gains (12–16 mm Hg), whereas those with initial monotherapy had estimated reductions of less than 10 mm Hg at Step 1. Several STPs (India, USA Kaiser Permanente, Canada) approached or exceeded 30 mm Hg only after longer escalation (Figure 6a). To achieve a ≥20 mm Hg SBP reduction, HEARTS 2.0 required 1.5 months and WHO Algorithm-1 (combination therapy) 2 months, compared with 3–5 months for other STPs.

Under the real-world HEARTS scenario, differences between STPs narrowed and estimated SBP reductions generally plateaued at 10–18 mm Hg. STPs with more treatment steps showed larger losses, as fewer patients reached later steps. Most of the estimated BP reduction occurred at Steps 1 and 2. WHO Algorithm-1 (combination therapy) and HEARTS 2.0 produced the largest estimated SBP reductions (16–18 mm Hg), while Ethiopia and WHO Algorithm-2 (monotherapy) produced the smallest (<11 mm Hg; Figure 6b).

### Exploratory analysis of pill burden and medication adherence

At the final treatment step, two of the 28 STPs (Dominican Republic and Mexico ISSSTE) required one pill (a triple SPC). Six required two pills (Barbados, Bermuda, British Virgin Islands, Grenada, Guyana and St. Kitts and Nevis), 19 required three, and Panama required four.

Under the real-world HEARTS scenario, adjusting for pill burden reduced estimated SBP lowering by 2.8 mm Hg on average across STPs (range 0.0–6.7 mm Hg). The loss was concentrated in separate-pill STPs (mean loss 4.2 mm Hg, range 0.2–6.7 mm Hg). The 11 SPC-based STPs were largely unaffected (mean loss: 0.5 mm Hg; range 0.0–2.2 mm Hg); the larger losses in Dominica and St. Lucia (2.2 mm Hg each) reflect the addition of separate pills at later steps. [Supplementary Table S3]

Under full escalation, the estimated loss in SBP lowering attributable to reduced adherence increased with pill burden, reaching 9.8–12.8 mm Hg at the final step of three-pill pathways and 17.5 mm Hg for Panama’s four-pill pathway. HEARTS 2.0, which combines three pills (triple SPC + hydrochlorothiazide + spironolactone) in the final step, had an estimated loss of 12.4 mm Hg, as the model assumed a multiplicative reduction in relative adherence with every additional pill beyond the first, including those added to an SPC.

## DISCUSSION

Our findings suggest that STP architecture shapes both the magnitude and speed of model-estimated BP reduction. Achieving BP control earlier reduces the time patients live with uncontrolled BP and their exposure to risk of cardiovascular events and death. More effective regiments and shorter intensification intervals were projected to produce larger, earlier SBP reductions. Rapid escalation alone was insufficient without effective regimens, while fewer steps did not necessarily produce greater SBP reductions, although fewer transitions may reduce opportunities for delayed intensification.

Under the real-world HEARTS treatment-progression scenario, STPs lost 27–63% of the SBP lowering efficacy estimated under full escalation. STPs with more steps appeared particularly vulnerable, while those with more effective initial steps retained more of their estimated efficacy. This highlights the value of achieving substantial BP lowering at Steps 1 and 2 when subsequent intensification may be delayed or incomplete. Initial combination therapy produced substantially greater early SBP reductions than monotherapy, and adding another antihypertensive class generally produced greater incremental SBP reductions than dose escalation within a single class, consistent with previous evidence.(21, 22) Recent evidence also suggests that low-dose combinations can achieve greater BP lowering without a proportional increase in treatment discontinuation or adverse effects.(23)

The recently launched HEARTS 2.0 combines several favorable characteristics: an initial two-drug combination, two-week follow-up, rapid escalation toward a triple-drug single-pill combination, and the addition of a fourth drug for resistant hypertension. The goal is timely rather than aggressive treatment intensification, while preserving individualized clinical judgment. STPs with more treatment steps may eventually achieve similar SBP reductions but create more opportunities for therapeutic inertia and require patients to remain engaged through more clinic visits and treatment changes. This may increase treatment burden, non-adherence, missed clinic visits, and loss to follow-up, particularly where access to healthcare is limited.(24–26)

In our additive model, team-based care was projected to offset much of this loss from incomplete treatment progression. Sensitivity analyses using alternative estimates of team-based care effects supported this finding, albeit with narrower differences between physician and non-physician titration. The benefits of team-based care, particularly non-physician titration, likely reflect more frequent contact and timely treatment escalation. (18, 27, 28) Prior research also suggests that non-physician providers are more likely to adhere to protocol-specified intensification and are less likely to introduce variability in clinical decision-making compared with physicians.(29)

Another factor that attenuates the expected BP-lowering benefit of otherwise effective STPs is pill burden.(30) Our exploratory analysis demonstrated the greatest estimated losses in regimens relying on multiple separate tablets. This is clinically important because improving adherence alone can produce substantial BP reductions without additional medication; observational evidence suggests that addressing non-adherence can lower SBP by approximately 20 mm Hg or more.(31, 32)

Our findings regarding CVD risk also reinforce the importance of integrating BP management within broader cardiovascular prevention—the *raison d’être* of HEARTS 2.0. Combining BP therapy with a statin roughly doubled the model-estimated CVD relative risk reduction achieved through antihypertensive medicines alone and reduced the differences in RRR between STPs. Unlike antihypertensive therapy, statins are generally initiated at a defined intensity without requiring repeated stepwise escalation, making their effects less susceptible to delays in treatment intensification.

However, their realized benefit also depends on appropriate prescribing, access, adherence, and persistence, which were not modelled here. These findings supported the transition towards integrated cardiovascular–kidney–metabolic care under HEARTS 2.0, with hypertension as an entry point for addressing multiple modifiable risk factors.

Previous work using BPmodel.org estimated the efficacy of individual regimens in heterogeneous clinical care in a US population of older adults, but did not explicitly model complete treatment pathways, protocol-specified intensification intervals, or implementation scenarios.(33) Our study evaluates entire STPs across multiple countries, incorporating step-specific BP-lowering efficacy and implementation-related treatment progression. This distinction matters because large-scale implementation programs rely on STPs to guide treatment consistently across facilities and clinical teams. STP architecture is therefore a modifiable program-level factor that may influence BP-lowering effectiveness.

For ministries of health and hypertension programs, the policy question extends beyond whether to adopt STPs to which STP can deliver timely and sustained BP control within local health-system constraints. Our results favor STPs that combine effective initial regimens with timely treatment intensification and shorter follow-up intervals. However, predicted pharmacological efficacy must be considered alongside local health-system feasibility. The selected regimens must be acceptable to patients and clinicians, tolerable, affordable, and reliably and easily accessible to patients. For example, the benefits of dual- or triple-drug SPCs cannot be realized where such products are unavailable or unaffordable.(34) Even when medicines are available through procurement and supply chains, the absence of point-of-care dispensing, inconvenient pharmacy locations, and limited opening hours may hinder patient access. STP selection should also be aligned with workforce capacity and service-delivery arrangements that enable timely follow-up and treatment intensification.

This study has several limitations. First, BPModel.org estimates reflect average trial-derived BP-lowering efficacy, whereas individual responses may vary. Second, all STPs were evaluated at a common baseline SBP of 154 mm Hg because baseline BP data from HEARTS in the Americas were unavailable. Third, the implementation model used deterministic, probability-weighted cohort averages rather than individual patient transitions. Common transition-specific probabilities of non-escalation were applied across STPs and did not account for differences in regimen composition, BP response, tolerability, or other contextual factors influencing treatment intensification. The cross-sectional treatment distributions used for the real-world HEARTS scenario included both controlled and uncontrolled patients and were derived from programs with different populations and treatment regimens from those in the Americas. They therefore provide an illustrative proxy for incomplete treatment progression rather than a direct estimate of therapeutic inertia.

Fourth, the exploratory pill-burden analysis assumed that BP-lowering efficacy changed proportionally with adherence and extrapolated the pooled adherence difference between SPC and free-equivalent therapy to each additional pill, although the source meta-analysis did not estimate a dose-response relationship by pill count. Fifth, team-based care effects were applied uniformly across STPs and assumed to be additive and independent of regimen composition. The model also does not capture medicine availability, affordability, adverse events, patient heterogeneity, implementation feasibility, and health system capacity. Accordingly, the effectiveness estimates represent model-based projections incorporating selected implementation determinants rather than measures of programmatic effectiveness. Finally, international comparisons were based on selected STPs rather than head-to-head empirical comparisons. Future research should validate these projections against longitudinal program data on achieved BP reduction and treatment progression.

## CONCLUSION

This modelling study estimated the BP-lowering efficacy of STPs used across the Americas and selected settings globally and their effectiveness under alternative implementation scenarios. STPs combining initial regimens with greater estimated BP-lowering efficacy, timely escalation, and shorter follow-up intervals were projected to deliver larger BP reductions earlier, while incomplete treatment progression and pill burden could substantially erode these gains. Adding statin therapy further increased projected CVD risk reduction, supporting the integration of BP and lipid management within a comprehensive cardiovascular risk approach. STPs that achieve substantial BP lowering early in treatment, supported by team-based care and reliable access to medicines, may help health systems translate these potential benefits into routine practice.

## Data Availability

All data produced in the present study are available upon reasonable request to the authors.

## AUTHOR CONTRIBUTIONS

AR* and PO* conceived the study. GS, PO* and AR compiled the standardized treatment protocols. GS extracted the data from BPModel and conducted the analysis under AR*’s supervision. GS, PO*, and AR* wrote the first draft of the manuscript. GS and MLRC developed the figures. AS, AES, AEM, AR, NW, PKW, NC, JWB and DJD critically reviewed the manuscript and provided suggestions. All authors approved the final version of the manuscript. PO* and AR* contributed equally as senior authors.

## CONFLICTS OF INTEREST

AES has received speaker honoraria from Servier, AstraZeneca, Medtronic, Omron, Novo Nordisk, Sky Labs and Roche and serves on scientific advisory boards for Medtronic, Roche/Alnylam, AstraZeneca, Servier, and Sky Labs.

## DISCLAIMER

MLRC, AR, and PO are consultants or staff members of the Pan American Health Organization (PAHO). The authors hold sole responsibility for the views expressed in the manuscript, which may not necessarily reflect the opinion or policy of the Pan American Health Organization (PAHO).

